# *PMS2CL* n.1183_1186del arose more than 2200 years ago, is a common founder variant in the Ashkenazi Jewish population, and is not disease-associated

**DOI:** 10.64898/2026.12.01.26369336

**Authors:** Nurdan Kuru, Shareef Khalid, Evan Weber, Rachel Millson, Charlie F. Rowlands, Sophie Allen, Clare Turnbull, Jordan Lerner-Ellis, Adam Siepel, William D Foulkes

## Abstract

**Purpose:** *PMS2*-associated Lynch syndrome is caused by germline pathogenic variants in the mismatch repair gene, *PMS2*. Interpretation of variants at the *PMS2* locus is challenging, because they may map to *PMS2*, the processed pseudogene *PMS2CL*, or both, hampering clinical actionability. Having identified the *PMS2CL* variant NR_002217.1:n.1183_1186del (rs538356005) in a clinical molecular diagnostic laboratory, we wished to thoroughly investigate this variant to confirm pseudogene localization and establish its origin, age and pathogenicity.

**Methods:** We reviewed genetic testing records at two Canadian clinical molecular diagnostic laboratories, and surveyed gnomAD and *All of Us* for this variant. In 10,002 *All of Us* genomes, we dated the allele based on patterns of haplotype decay and reconstructed its genealogy and local ancestry.

**Results:** The *PMS2CL* variant NR_002217.1:n.1183_1186del is incorrectly reported pathogenic (3*) in ClinVar (ID: 91333) as the *PMS2* variant NM_000535.7:c.2243_2246del. It is an ancient founder variant arising between approximately 2,209 and 4,561 years ago and is present on 3.4% of Ashkenazi Jewish alleles, around twenty times higher than in non-Ashkenazi populations. It is only present on the pseudogene, *PMS2CL*. It is benign, not pathogenic.

**Conclusion:** This ancient Ashkenazi-enriched founder allele resides on *PMS2CL*, not *PMS2*, and should be reclassified as benign and redesignated NR_002217.1:n.1183_1186del.

## Introduction

PMS2 is one of four mismatch repair (MMR) proteins that, when mutated, result in increased susceptibility to tumors lacking MMR functions^1^. Of the four responsible genes, *MLH1, MSH2, MSH6* and *PMS2*, the latter is the most difficult to analyze because of 15 pseudogenes near the coding gene at chromosome 7p22.1^2-4^. Most challenging for molecular genetic analysis is the processed pseudogene *PMS2CL*, which has almost identical (~98% shared) nucleotide sequence for exon 9 and exons 11-15, but lacks exon 10, allowing anchoring of a long-range PCR primer in this exon and thus permitting distinction of *PMS2* from *PMS2CL*^4^. The *PMS2CL* pseudogene lies within a 100-kb inverted duplication, 700 kb centromeric to *PMS2* itself on 7p22.1 and gene conversion events can occur^5^. Initially, germline pathogenic variants (GPVs) in *PMS2* were obscured and not detected due to the presence of this pseudogene^4^, but the reverse, misclassification of *PMS2CL* variants to *PMS2*, is increasingly recognized^6-9^. This confusion between *PMS2* and *PMS2CL* is important in clinical molecular genetic testing laboratories as variants at this locus can be very frequent in some populations, and GPVs in *PMS2* are associated with both Lynch syndrome and constitutional MMR deficiency^1,10,11^.

As part of routine molecular genetic analysis of germline DNA from patients seen in Hereditary Cancer Clinics at the McGill University Health Centre (MUHC) and the Jewish General Hospital, Montreal, we identified the *PMS2CL* variant NR_002217.1:n.1183_1186del (NC_000007.14:g.6746152_6746155del; rs538356005, hereafter the “*PMS2CL* deletion”) in several persons who were, based on their personal and family history of cancer, unlikely to be heterozygotes for GPV in *PMS2*. Based on their self-reported ancestry or surnames, a large proportion of carriers were likely to have significant Ashkenazi Jewish (AJ) ancestry. This variant has been reported to be present in *PMS2CL* only^9^, without specification of ancestry, however the equivalent variant at the homologous position in *PMS2* (NM_000535.7:c.2243_2246del (p.Lys748fs)) is reported on ClinVar as being pathogenic (with a 3* expert review classification as of October 19^th^ 2026)^12^. The *PMS2CL* deletion was notably absent from ClinVar^12^. Because of this uncertainty, we set out to investigate this variant in more detail from a population genetics perspective.

Although targeted molecular analyses have shown that this deletion resides on *PMS2CL* rather than *PMS2*^*9*^, its population distribution and founder history have not been defined. We therefore used phased whole-genome sequence data from *All of Us* to test whether the variant resides on a single founder haplotype, estimate its age from patterns of haplotype decay, determine its ancestral background by local ancestry inference, and ask whether its frequency in AJ-related individuals is consistent with a single founder origin.

## Materials and Methods

We studied two clinical molecular genetics datasets: Optilab-MUHC (Montreal) and Diagnostic Medical Genetics, Mount Sinai Hospital (MSH), Toronto. We additionally reviewed data in gnomAD v4.1.1 and *All of Us*.

At MUHC-Optilab, and MSH, a query of all germline genetic tests in which *PMS2* was included was performed (MUHC, from 08/22 to 08/26, and MSH, from 01/13 to 11/25). All cases in which the variant of interest was identified were queried. Self-reported ethnicity and cancer status (affected vs. unaffected, cancer type) were extracted from internal laboratory databases.

Ancestry-stratified counts (including delineation of AJ ancestry) were retrieved via the downloadable gnomAD v4.1.1 chr7 variant VCFs.

From phased whole-genome sequence data for the 414,777 individuals in *All of Us*, we constructed a subset of 10,002 sampled at random across broad ancestry groups and containing 57 copies of the deletion. We dated the allele on this panel using two independent estimators—GEVA^13^ and a simple estimator developed here, closely related to previously described haplotype-length methods (Supplementary Material). In addition, genealogies across the *PMS2*/*PMS2CL* region were inferred with SINGER^14^ on a separate carrier-enriched set of 500 individuals.

Because self-reported AJ ancestry was not available in *All of Us*, likely AJ individuals were identified genetically from IBD sharing and community detection, validated by enrichment for known AJ founder alleles. Local ancestry at the *PMS2CL* locus was inferred against AJ, European (EUR), Admixed American (AMR) and African (AFR) reference panels from non-carrier individuals. All four procedures are described in the Supplementary Material.

This study was approved by MSH (REB 13-0124-C) and MUHC (2027-13087) Research Ethics Boards.

## Results

At MUHC-Optilab, 4,955 germline tests were performed in which the *PMS2* gene locus was included. The variant of interest was identified 31 times in individuals from 30 families (including one sibling pair). Of the 31 cases, 23 reported (at least partial) AJ ancestry; the remaining eight had no reported AJ ancestry. Carriers were strongly enriched among AJ patients, 23/487 *vs*. 8/4,468 (OR 27.6, 95% CI 12.3 to 62.1; Supplementary Table 1). *PMS2* long-range PCR was performed in 17 of these cases, with the variant localized to *PMS2CL* in all instances. In one case, long-range PCR was not performed, but the variant could confidently be localized to *PMS2CL* as the subject’s sibling had long-range PCR confirming pseudogene localization. Of these 18 cases, 14 were AJ, and four had no reported AJ ancestry.

Of the 31 cases, 17 patients were unaffected and 14 had a cancer diagnosis. In one case, the patient had a cholangiocarcinoma showing absent staining of MLH1 and PMS2 on immunohistochemistry, with absent *MLH1* promoter methylation and no *BRAF* V600E mutation. However, long-range PCR for this case was negative. Another patient had an MLH1/PMS2-deficient gastric cancer, but the tumor had *MLH1* promoter hypermethylation. No other cases of MMR-deficient (MMRd) cancers were observed in this cohort.

Confirmatory data were available from MSH (Toronto). The variant of interest was observed in 0.4% (55/14,960) of cases that included *PMS2* sequencing and was confirmed by long-range PCR to be in the pseudogene (*PMS2CL*) in all 55 cases. Of these, 36 reported ancestry, of whom 24 (66.7%) were AJ. Only 2/55 (3.6%) had colon cancer, and only 3/47 carrier females (6.4%) had endometrial cancer. Of the 2 individuals who had colon cancer, 1 had a co-occurring pathogenic *PMS2* variant (confirmed to be in *PMS2* by long-range PCR). Most individuals who were tested had either breast cancer (24/55 or 43.6%, all of whom were female) or were unaffected (13/55 or 23.6%) or had cancers unrelated to *PMS2*. Of the 50 individuals who were either unaffected or had cancers unrelated to *PMS2*, six had co-occurring GPVs (*CHEK2, PALB2, APC* I1307K risk factor allele x 2, *BRCA1* x 2).

Further confirmation was obtained by analysis of ancestry-stratified variant counts in gnomAD v4.1.1. These demonstrated individuals of genetically determined AJ-like ancestry to have the highest allele frequency for the *PMS2CL* deletion among collated ancestries (942/27,690 (3.4%); Supplementary Table 2). Frequency of the deletion was 20-fold higher in AJ than non-AJ individuals. We observed large numbers of apparent homozygote carriers, comprising 0.27% (38/13,845) of all AJ-like individuals, with deviation from Hardy-Weinberg equilibrium likely resulting in part from technical inflation of homozygote calling.

Across the 414,777 sequenced individuals from *All of Us*, we identified 2,590 heterozygous and 22 homozygous carriers of the *PMS2CL* deletion. Among listed ancestries, individuals of European and admixed genetic ancestry had the highest allele frequency, at 0.39% and 0.24% respectively; carriers clustered tightly in the top three principal components (Supplementary Figure 1). Because Ashkenazi Jewish ancestry is not labelled in *All of Us* and falls within the European group, we ascertained AJ-like individuals genetically (Materials and Methods); within this group the deletion was markedly enriched, 10–16 times the rate in non-AJ individuals, independently confirming in *All of Us* the Ashkenazi enrichment seen in gnomAD.

The genomic region surrounding the *PMS2CL* deletion contains few other mutations, making application of conventional methods for allele-age estimation difficult. We therefore applied two independent methods dating alleles from haplotype decay, using a recombination rather than a mutation clock: our own estimator and GEVA. Both methods were applied to our 10,002-individual panel, including 57 carrier haplotypes. Over a 5-Mb window centered on the deletion, the decay estimator yielded 102.3 generations (95% CI 78.9 to 135.1) and GEVA 162.9, or about 2,864 years (2,209 to 3,783) and 4,561 years at 28 years per generation (Table 1). For comparison, we applied the same estimators to six AJ founder variants with published ages (Supplementary Table 3). Both estimators fell within a factor of 1.7 of the published values for *HEXA* 1278insTATC, *ELP1* and *F11* type III. Agreement was poorer for *GBA1* N370S and *APC* I1307K, but these variants have wide ranges of previously estimated ages, and it has been noted that *GBA1* N370S is difficult to date with confidence^20^. For visualization, we also assembled a carrier-enriched set of 500 individuals, drawn from our 10,002-individual panel together with additional carriers from *All of Us*, and used it to reconstruct ancestral recombination graphs (ARGs) using SINGER. SINGER placed all carrier haplotypes in a single well-defined clade (Figure 1a), consistent with a single founder mutation.

**Table 1.** Age estimates for the *PMS2CL* deletion and six AJ founder alleles. Ages in generations. Confidence intervals from 500 bootstrap replicates. Published values are previous estimates for the same alleles.

| **Variant** | **Haplotype Decay** | **95% CI** | **GEVA** | **Published** |
|---|---|---|---|---|
| *HEXA* 1278insTATC | **39.4** | 19.6–67.3 | **31.1** | 40 (30–50) |
| *ELP1* FD | **38.8** | 22.1–69.6 | **44.8** | 29 or 52 |
| *F11* type II | **53.7** | 39.8–77.6 | **164.3** | 120 or 189 |
| *F11* type III | **38.0** | 28.4–50.8 | **52.6** | 31 |
| *GBA1* N370S | **232.0** | 192.1–290.5 | **216.9** | 25–36, 48, or 104 to 147 |
| *APC* I1307K | **33.5** | 21.0–48.9 | **237.8** | 106 (86–129) |
| *PMS2CL* deletion | **102.3** | 78.9–135.1 | **162.9** | — |

**Figure 1.**
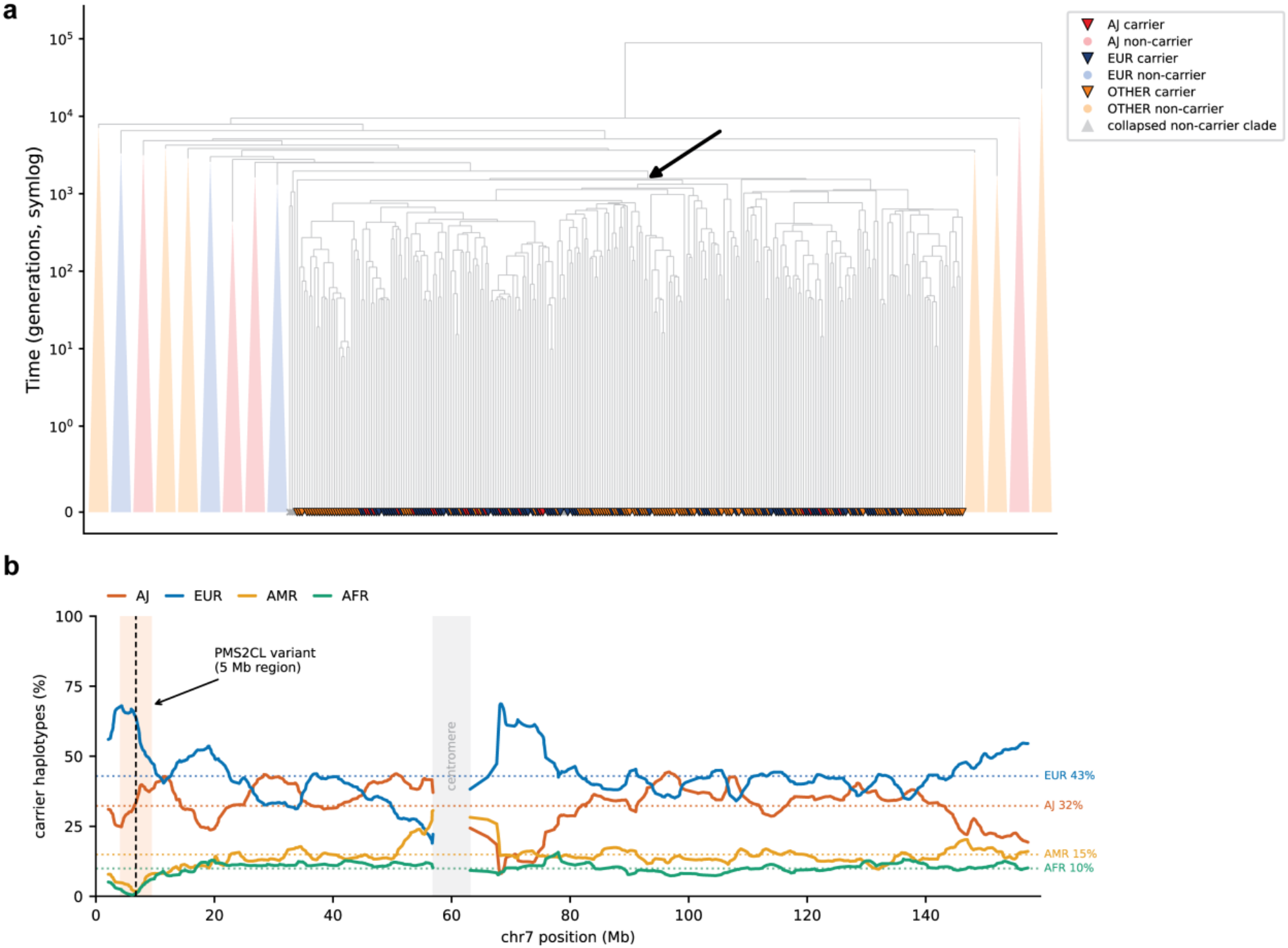
The *PMS2CL* deletion is carried on a single founder haplotype of European ancestry. (a) SINGER local genealogy of the *PMS2CL* deletion carrier haplotype. All carrier haplotypes cluster in a single founder clade, marked by the arrow. (b) Local ancestry of *PMS2CL* deletion carrier haplotypes along chromosome 7. Proportion of carrier haplotypes (%) assigned to AJ, EUR, AMR, and AFR local ancestry, inferred with RFMix.

Carrier haplotypes occur in individuals of diverse ancestry, including AJ-like, EUR, AMR, AFR and Middle Eastern (MID). Yet, across the 5-Mb region surrounding the deletion, every carrier haplotype carries AJ or EUR local ancestry at the *PMS2CL* locus, independent of genome-wide ancestry (RFMix^15^; Supplementary Table 4), while across the rest of chromosome 7 the four ancestries are far more evenly represented (Figure 1b). This localized enrichment, alongside the monophyly of carriers in the ARG, points to a single founder haplotype spread by admixture rather than recurrent mutation.

## Discussion

We find that the *PMS2* variant rs538356005 resides on the processed pseudogene *PMS2CL*, not on *PMS2*, and is benign, not pathogenic. It appears to be an ancient founder variant, enriched in AJs but considerably older than the modern AJ founder population. Even the minimum of our estimated range of ages, at 78.9 generations (~2,200 years), substantially predates current estimates for AJ founder events. Carmi et al.^16^ date the formation of the AJ founder population to a bottleneck of about 350 individuals 25–32 generations ago (roughly 700–900 years ago), and Waldman et al.^17^ show from ancient DNA that this population was already established by the 14th century. Accordingly, our estimates for AJ founder alleles (*HEXA* 1278insTATC, *ELP1* and *F11* type III) are 31–53 generations (Table 1). At the same time, we estimate that the *PMS2CL* deletion arose considerably later than the 12–25 kyr divergence (~425–900 generations) of the European and Middle Eastern ancestral populations that later contributed to AJs, placing its origin between the post-glacial repopulation of Europe from Near Eastern sources and the emergence of the AJ founder population.

rs538356005 is carried on a shared *PMS2CL* founder haplotype rather than representing recurrent *PMS2* variation. Carrier haplotypes form a single clade in the local genealogy and reside on an AJ/EUR background at the *PMS2CL* locus even in AMR- and AFR-labelled individuals, so admixture, rather than independent recurrence, best explains its presence in non-European groups. Its high frequency in AJs has a separate explanation. Because modern AJs derive roughly half of their ancestry from a European source acquired largely before the late-medieval bottleneck^16,18^, an allele already segregating at low frequency in ancestral Europeans could have been carried into the AJ gene pool and then amplified by drift through the founder event and subsequent expansion. This is the mechanism invoked for other high-frequency AJ alleles that are too common to plausibly derive from a single late-medieval founder copy, such as *APC* I1307K which is associated with a 1.5- to 2-fold increase in colorectal cancer risk^19,20^.

The clinical relevance of this work is clear. We confirm that this variant is present on *PMS2CL*, and from all datasets and clinical samples analysed has never been detected to undergo gene conversion to lie in *PMS2*. Nevertheless, the corresponding *PMS2* deletion is listed in ClinVar with a 3* classification of pathogenicity from InSiGHT, the Variant Curation Expert Panel (VCEP). We demonstrate substantial enrichment of this allele in the AJ population, presumably resulting from genetic drift. In view of some of the ClinVar entries, it is important that molecular genetic laboratories and clinical cancer genetics services are aware that this variant is benign and not associated with MMRd disorders.

## Data Availability

This study used data from the All of Us Research Program's Controlled Tier Dataset v8 (release R9; cdrv8), accessible to authorized researchers on the Researcher Workbench (https://workbench.researchallofus.org/). gnomAD v4.1.1 data are publicly available at https://gnomad.broadinstitute.org/. Clinical laboratory data are summarized in the manuscript.

## Acknowledgement

We gratefully acknowledge *All of Us* participants for their contributions, without whom this research would not have been possible. We also thank the National Institutes of Health’s *All of Us* Research Program for making available the participant data examined in this study.

## Data availability

This study used data from the All of Us Research Program’s Controlled Tier Dataset v8 (release R9; cdrv8), accessible to authorized researchers on the Researcher Workbench (https://workbench.researchallofus.org/).

