## Supplementary Material for "*PMS2CL* n.1183_1186del arose more than 2200 years ago, is a common founder variant in the Ashkenazi Jewish population, and is not disease-associated"

#### DATA AND COHORT

##### Variant nomenclature

The focal deletion has historically been reported against *PMS2* as NM_000535.7:c.2243_2246del (p.Lys748fs). In the GRCh38 gnomAD (*unphased*) and All of Us (*phased*) VCFs, it is correctly represented as a deletion at the *PMS2CL* locus as chr7:6,746,151TAGAA>T, corresponding to the genomic deletion NC_000007.14:6746152_6746155del. Because the variant resides on the pseudogene rather than the functional gene, its correct HGVSc designation against *PMS2CL* is NR_002217.1:n.1183_1186del (rs538356005).

##### Ashkenazi Jewish (AJ) identity-by-descent (IBD)-connected cohort definition

For AJ-related label construction, European-ancestry samples were first extracted from the phased *All of Us* VCFs. Monomorphic sites within this subset were removed before IBD inference. hap-ibd[1] was run chromosome by chromosome, and chromosomes with clear inflation of IBD segment counts were excluded from graph construction. The final graph analysis used 17 retained autosomes.

Pairwise IBD sharing was summarized by summing segments between 3 and 30 cM across the retained chromosomes. These totals were used as edge weights in a graph with individuals as nodes. Louvain community detection[2] identified a dense 104-individual community, which was used as the high-confidence AJ IBD core. This core was checked for enrichment of known AJ founder alleles, including *GBA1* N370S and the *FD/ELP1* founder variant, and by review of ancestry principal components.

To extend the AJ-related call set, hap-ibd was then run on the 10,002-sample *All of Us* dataset using the same retained autosomes. For each non-core individual, we summed IBD sharing to the 104-person core, counting only segments with exactly one endpoint in the core. Individuals sharing at least 400 cM with the core were added to the AJ-like IBD-connected cohort. After PCA and founder-marker review, likely false positives were removed, producing a final AJ-like cohort of 318 individuals. Principal components in Supplementary Figure 1 are the ancestry PCs provided by the *All of Us* Research Program; carriers of chr7:6,746,151TAGAA>T were projected onto them and highlighted.

##### Analyzed panels and carrier haplotypes

The primary analysis set contained 10,002 individuals, including 57 carrier haplotypes. Carrier haplotypes were assigned directly from phased genotypes at chr7:6,746,151TAGAA>T. For heterozygous carriers, genotype 0|1 contributed the second haplotype and genotype 1|0 contributed the first haplotype. Homozygous carriers, encoded as 1|1, contributed both haplotypes. All ARG, local ancestry, and paralog-specific analyses were performed at this haplotype level.

Six AJ founder alleles with published ages serve as controls. Supplementary Table 3 lists them with the coordinates used here and the ages reported in the literature. Where two studies give different ages for the same allele we kept both rather than choosing between them. Only three of the nine published values come with an interval.

#### Genotype-quality filtering and paralog quality control

*PMS2* and its pseudogene *PMS2CL* are nearly identical in sequence, so short reads originating from one locus can mismap to the other, generating spurious carrier calls across this segmentally duplicated region. Excluding calls with a genotype quality below 30 removes the least reliable of these before analysis. This is the first stage of a two-stage procedure; the second uses sequence differences between the two loci.

Homologous *PMS2* and *PMS2CL* intervals were aligned with minimap2[3], and paralog-specific variants (PSVs) were defined as positions where *PMS2* and *PMS2CL* carry different reference bases. The aligned *PMS2CL* interval spanned chr7:6,735,791-6,754,337 and contained 222 candidate discriminating positions. PSV sites present in the phased VCF were queried on each carrier haplotype, which was then scored by counting *PMS2*-like and *PMS2CL*-like alleles.

The carrier-enriched ARG set contained 272 carrier haplotypes after accounting for phase and homozygous carriers. We excluded 24 that carried *PMS2*-like alleles at PSV sites, these also having lower mapping quality on average, leaving a high-confidence subset of 248 haplotypes used to characterize the origin of the mutation.

### METHODS

#### The haplotype decay estimator

Everyone carrying a founder allele today inherited it on a piece of the same ancestral chromosome, and recombination shortens that piece at a known rate. The region around the deletion carries few other mutations, so conventional age estimators, including ARG-based approaches, which take much of their signal from mutations, have little to work with here. Additionally, GEVA[4] and ARG methods place that signal in a coalescent prior requiring an effective population size, which for an allele confined to one population and absent from the reference panels is not identified by the data. We therefore estimate the age of the carrier clade from the recombinational signal alone, using only a genetic map, phased haplotypes and a focal position.

Dating an allele from the length of the shared ancestral haplotype is well studied. Our estimator is related to a previously described haplotype-length framework[5] and extends it by inferring founder-haplotype endpoints from phased sequence data, masking the duplicated region, allowing right-censored sides, reconstructing the founder haplotype by carrier consensus, and correcting for chance matching with per-site non-carrier frequencies. Related approaches use the same haplotype-decay signal in fuller models, combining recombination with mutation accumulation and a copying model against non-carrier haplotypes to estimate the carrier time to the most recent common ancestor (TMRCA)[6], or estimating the first coalescent time of a focal chromosome under a combined mutation and recombination clock[7]. We estimate $t$, the age in generations of TMRCA of the carrier haplotypes. The mutation is at least as old as that ancestor, so $t$ is a lower bound on the age of the allele. Measure genetic distance in Morgans from the focal site and let $D$ be the distance at which a carrier haplotype first leaves the founder background. Every carrier lineage passes through exactly $t$ meioses, whatever the shape of the genealogy joining the carriers, so under the Haldane map function crossovers accumulate along a lineage as a Poisson process of rate $t$ per Morgan. $D$ is therefore exponentially distributed with rate $\lambda = t$.

Carrier haplotypes are those carrying the focal allele, one from a heterozygote and two from a homozygote. Haplotypes from individuals carrying no copy form the background, so the non-carrying haplotype of each heterozygous carrier is excluded, since a phasing switch close to the focal site would place founder sequence on it. Sites are retained only if their minor allele frequency in the background is at least 0.05, with carrier genotypes excluded from that filter. The unobserved founder haplotype is reconstructed as the majority allele among carriers still on the founder background at each retained site, and the scan ends where fewer than four remain. We mask ±20 kb around the focal site, or ±100 kb for *PMS2CL,* which lies in the segmental duplication that makes *PMS2* and *PMS2CL* ambiguous. Outward from the mask boundary, two consecutive mismatches with the founder haplotype end a segment, the breakpoint being the first site of that run. Segments reaching the window edge are censored. Distance is counted from the variant rather than the mask boundary, so that a haplotype recombining inside the mask is not recorded as a break with no distance behind it.

With $m$ breakpoints and $S$ the total distance searched in Morgans over all haplotype sides, $\hat{\lambda} = m / S$, the occurrence-exposure rate of survival analysis, and $SE(\hat{t}) / \hat{t} \approx 1/\sqrt{m}$. Sampling precision therefore depends mainly on the number of breakpoints found. Confidence intervals come from 500 non-parametric bootstrap replicates resampling whole individuals.

We also estimated the age separately from the left and right flanks. Both use the same carriers but different stretches of the genetic map, so an estimate that differs sharply between them is a warning that one side is not measuring the clock. A crossover is detected only once the recombined haplotype differs from the founder at two consecutive sites, so segments are measured slightly too long. We estimated the per-site probability of a chance match from non-carrier allele frequencies at the walked sites, converted it to the expected distance to the first run of two mismatches, and subtracted it from the mean observed segment. This correction was under 3% of the mean segment.

#### Validating the estimator

To check that the estimator recovers a known answer, we simulated carrier haplotypes with an age set in advance and ran the estimator on them (Supplementary Figure 2). Four conditions were tested at 100, 250 and 500 generations, with ten independent simulations per cell: the default settings; 57 carrier haplotypes, matching the *PMS2CL* panel; a founder haplotype carrying the rare allele at every site; and the 100 kb mask used for *PMS2CL*. We used the same simulations to compare settings, varying the number of consecutive mismatches that ends a segment and the point from which exposure is measured.

#### Age estimation

All decay-clock runs used identical settings, so differences between variants come from the data and not from tuning: $k = 2$, minimum vote 4, background minor allele frequency $\geq 0.05$, analysis half-window 2.5 Mb, 500 bootstrap replicates over individuals, and the strict background rule. The mask half-width was 20 kb for the controls and 100 kb for *PMS2CL*. GEVA was run on the same variants, the same panel and the same genetic maps, at Ne = 10,000, the value used throughout its documentation. We report its recombination clock only: the mutation and joint clocks are uninformative here, since the branch on which the deletion arose is expected to carry 0.007 to 0.033 mutations and finding none says nothing.

#### ARG implementation details

For SINGER[8], the VCF was restricted to biallelic, segregating SNPs with one record per position. SINGER was run for 2,750 iterations on a 500-individual carrier-enriched subset carrying 272 carrier haplotypes, in which all carriers were retained, and non-carriers were downsampled. Final iterations were converted to tskit tree sequences, and local trees overlapping the synthetic *PMS2CL* deletion proxy were analyzed. Because current ARG methods model biallelic SNPs and not indels, we encoded the chr7:6,746,151TAGAA>T deletion as chr7:6,746,152A>G for all analyses.

#### RFMix local ancestry inference

Local ancestry at the *PMS2CL* locus was inferred with RFMix[9] using a four-population reference panel of 400 noncarrier individuals (100 each of AJ, EUR, AMR, and AFR) drawn from a 10,002-sample phased chromosome 7 reference set, with all carriers as the query. Input was restricted to biallelic SNPs shared between the reference and query VCFs, matched exactly by chromosome, position, and REF/ALT alleles. RFMix was run with a GRCh38 genetic map (15 EM iterations, node size 5, two generations of expected admixture), and local ancestry was read from the output windows at chr7:6,746,151, or the nearest RFMix window. The analysis was performed both across a 5-Mb region spanning the deletion and across the whole of chromosome 7 (Figure 1b), the two differing only in whether the shared-SNP set was restricted to the 5-Mb interval. Because AJ and non-Jewish EUR ancestry are difficult to distinguish over short local haplotypes, AJ and EUR calls were also summarized jointly as European-like local ancestry.

#### Software

VCF manipulation and genotype queries used bcftools[10] and tabix[11]. IBD analyses used hap-ibd[1]. Community detection used Louvain clustering[2]. ARG inference used SINGER, with tskit[12] for tree-sequence analysis. Local ancestry inference used RFMix[9]. Allele age was estimated with GEVA[4] v1beta and with the haplotype decay estimator developed here, both reading the GRCh38 genetic map distributed in the Relate[13] input-files bundle (Zenodo record 15801307), a standard, widely used recombination map; the same map was used for RFMix, so a single recombination clock underlies all analyses. Downstream analyses were performed in Python using pandas[14] and custom scripts.

### RESULTS

#### Estimator accuracy

Across the four conditions and the three ages, mean estimates fall between 0.88 and 1.00 of the true value, the largest deviation being the 100 kb mask at 500 generations. Accuracy holds at the carrier count available for *PMS2CL*, with 57 haplotypes the means are 98.6, 246.5 and 501.5 generations for true values of 100, 250 and 500. It holds whether the founder haplotype carries common or rare alleles, so the method does not depend on the founder background being unusually easy to distinguish. Only the 100 kb mask shows a consistent bias, and that bias is downward, so it cannot inflate the PMS2CL estimate. The settings were fixed before the estimator was run on any real variant: requiring one mismatch instead of two inflates the age by 1.3 to 2.6 times, and measuring exposure from the mask boundary instead of the variant inflates it by 12 to 73 per cent.

#### Age estimates

Ages for the *PMS2CL* deletion and the six Ashkenazi founder controls, from both the haplotype decay clock and GEVA, together with the published estimates, are given in Table 1.

Three controls agree across all three sources. *HEXA* 1278insTATC gives 39.4 generations by the decay clock and 31.1 by GEVA, against 40 (30–50) in the literature. *ELP1* gives 38.8 and 44.8 against 29 or 52. *F11* type III gives 38.0 and 52.6 against 31.

*GBA1* N370S is where the decay clock departs furthest from the literature and where GEVA supports it. The published haplotype ages are 25–36 and 48 generations, while Slatkin's coalescent analysis gives 104 to 147. The decay clock gives 232 and GEVA 216.9. The Atlas of Variant Age[4], built by the GEVA authors from an independent panel, dates N370S at 280 generations. Three independent routes place this allele at four to six times the oldest published estimate.

Two controls go the other way. *F11* type II gives 53.7 by the decay clock against 164.3 by GEVA and 120 or 189 published. *APC* I1307K gives 33.5, 237.8 and 106 (86–129), disagreeing in both directions.

For the *PMS2CL* deletion the two methods converge despite sharing no machinery: 102.3 generations by the decay clock and 162.9 by GEVA, a factor of 1.6 apart and well inside the spread seen on the controls.

### SUPPLEMENTARY FIGURES AND TABLES

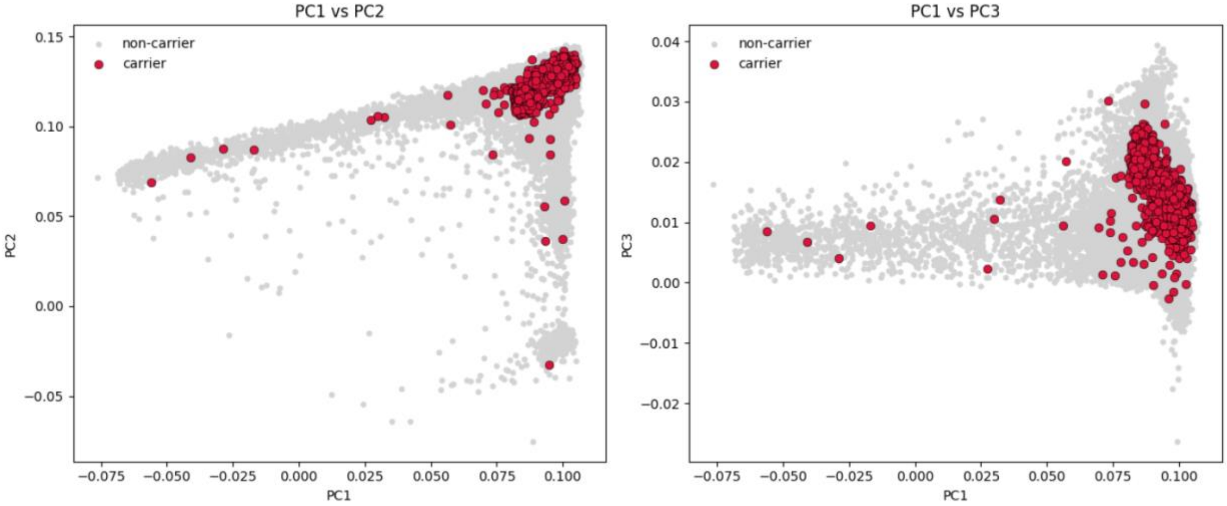


**Supplementary Figure 1. Principal component analysis of All of Us individuals with inferred European genetic ancestry.** Each point represents one individual of EUR ancestry, projected onto PC1, PC2 and PC3. Carriers of the *PMS2CL* deletion (NR_002217.1:n.1183_1186del) are shown in red and non-carriers in grey.

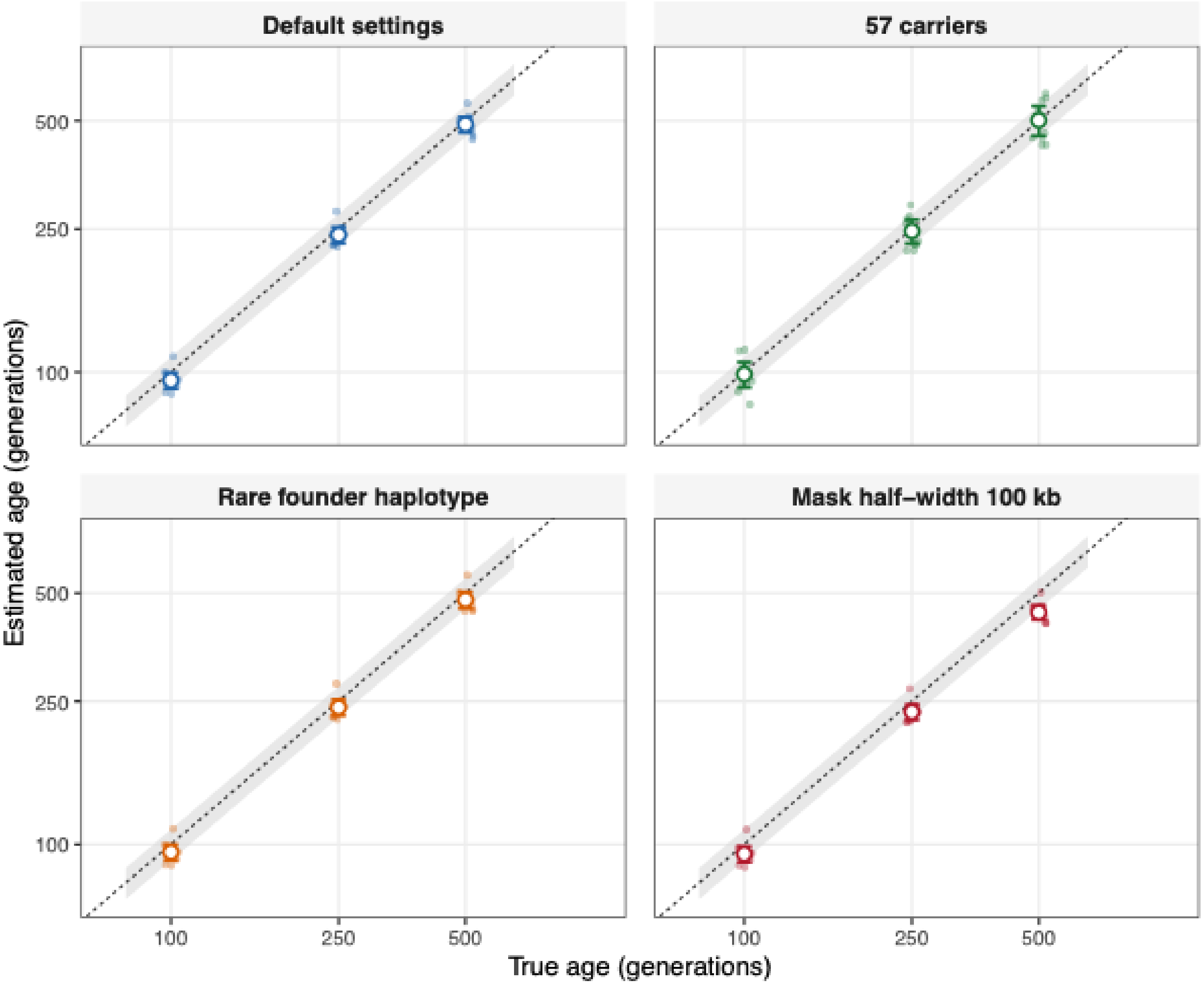


**Supplementary Figure 2. Accuracy against known ages.** The haplotype decay estimator applied to simulated data in which the true age is known, at 100, 250 and 500 generations, under four conditions: default settings (120 carrier haplotypes, 20 kb mask, founder haplotype carrying the common allele at 75% of sites); 57 carrier haplotypes, matching the *PMS2CL* panel; a founder haplotype carrying the rare allele at every site; and a 100 kb mask, as used for *PMS2CL*. Filled points are individual simulations, ten seeds per condition and age; open points are their mean with a 95% confidence interval. The dashed line is $y = x$ and the grey band ±10% of the true age.

**Supplementary Table 1.** *PMS2CL* n.1183_1186del carrier status by ancestry in the MUHC-Optilab clinical series. Odds ratio 27.6 (95% CI 12.3 to 62.1).

| | **Variant present** | **Variant absent** | **Total** |
| --- | --- | --- | --- |
| **AJ** | 23 | 464 | 487 |
| **Non-AJ** | 8 | 4,460 | 4,468 |
| **Total** | 31 | 4,924 | 4,955 |

**Supplementary Table 2. Frequency of the *PMS2CL* deletion NR_002217.1:n.1183_1186del in gnomAD v4.1.1.** Shown are the variant counts and frequencies for the *PMS2CL* deletion stratified by ancestry in the full gnomAD v4.1.1 cohort (summed exome and genome counts and frequencies across UK Biobank and non-UK Biobank datasets).

| Ancestry | Allele count | Allele number | Number of homozygotes | Allele frequency |
| --- | --- | --- | --- | --- |
| **Ashkenazi Jewish** | **942** | **27,690** | **38** | **0.034** |
| European (non-Finnish) | 1995 | 1,118,504 | 228 | 0.0018 |
| African/African American | 24 | 58,868 | 4 | 0.00041 |
| Admixed American | 147 | 55,214 | 26 | 0.0027 |
| Amish | 0 | 854 | 0 | 0 |
| East Asian | 0 | 40,330 | 0 | 0 |
| European (Finnish) | 31 | 61,072 | 1 | 0.00051 |
| Middle Eastern | 4 | 5194 | 1 | 0.00077 |
| South Asian | 58 | 81,702 | 9 | 0.00071 |
| Remaining | 209 | 57,738 | 10 | 0.0036 |
| **Total (non-AJ)** | **2468** | **1,479,476** | **279** | **0.0017** |
| **Total (all)** | **3410** | **1,507,166** | **317** | **0.0023** |

**Supplementary Table 3. Variants analyzed and previously published age estimates.** Values were re-read from the source publications. Coordinates were confirmed against ClinVar; each GRCh38 position is the focal position passed to every estimator.

| Variant | rsID | GRCh38 | Age (gen) | Interval | Source |
|---|---|---|---|---|---|
| *HEXA* 1278insTATC | rs387906309 | 15:72,346,580 | 40 | 30–50 | Frisch et al. 2004[15] |
| *ELP1* FD | rs111033171 | 9:108,899,816 | 29 | — | Colombo 2000[16] |
| *ELP1* FD | rs111033171 | 9:108,899,816 | 52 | — | Risch et al. 2003[17] |
| *F11* type II | rs121965063 | 4:186,274,193 | 120 or 189 | — | Goldstein et al. 1999[18] |
| *F11* type III | rs121965064 | 4:186,280,258 | 31 | — | Goldstein et al. 1999[18] |
| *GBA1* N370S | rs76763715 | 1:155,235,843 | 25-36 | | Colombo 2000[16] |
| *GBA1* N370S | rs76763715 | 1:155,235,843 | 48 | 32-68 | Diaz et al. 2000[19] |
| *GBA1* N370S* | rs76763715 | 1:155,235,843 | 104-147 | 26–199 | Slatkin 2004[20] |
| *APC* I1307K | rs1801155 | 5:112,839,514 | 106 | 86–129 | Greenwood et al. 2010[21] |

* Slatkin reports the expected time to the most recent common ancestor of carrier chromosomes under nine demographic scenarios; values given are the range of those estimates and the union of their 95% credible sets.

**Supplementary Table 4.** Local ancestry composition of the 248 high-confidence *PMS2CL* deletion carrier haplotypes in the carrier-enriched *All of Us* ARG dataset. Rows indicate the genome-wide ancestry label of individuals carrying the *PMS2CL* deletion, and columns show the inferred local ancestry assignment of the corresponding carrier haplotypes across the 5-Mb region surrounding the *PMS2CL* locus, with AJ-like and EUR local ancestry reported jointly as European-like. To comply with the All of Us Data and Statistics Dissemination Policy, which prohibits reporting participant counts of 20 or fewer, genome-wide ancestry groups outside AJ-like and EUR were combined as “Other.”

| Ancestry Label | # Carrier Haplotypes | AJ & EUR | AFR | AMR | AJ/EUR Local Ancestry (%) |
| --- | --- | --- | --- | --- | --- |
| AJ-like | 78 | 78 | 0 | 0 | 100% |
| EUR | 44 | 44 | 0 | 0 | 100% |
| Other (AFR, AMR, MID) | 126 | 126 | 0 | 0 | 100% |
| Total | 248 | 248 | 0 | 0 | 100% |
